# Multimodal data-driven characterization of the recovery process of individuals with Spinal Cord Injury after robotic-assisted gait training

**DOI:** 10.64898/2026.12.07.26369820

**Authors:** Sara González-Expósito, Clara B. Sanz-Morère, Lucía Simón-Vicente, Clara Sánchez-del-Valle, Ángela Alonso, Mathilde Panier, Diana Herrera-Valenzuela, Laura Blanco-Coloma, Lucía García-González, Esther López-López, Carolina Redondo-Galán, Ana de los Reyes, Josep M. Font-Llagunes, Juan C. Moreno

## Abstract

**Aims:** To identify clinically relevant metrics for assessing rehabilitation outcomes and to explore relationships between changes across measurement domains during recovery after spinal cord injury (SCI).

**Methods:** In this longitudinal observational study, patients underwent 40 Lokomat sessions and were assessed at four time points: PRE, MID, and POST rehabilitation, and at a 1-month follow-up. Assessments covered five domains: functional and mobility outcomes with clinical tests, muscle strength, gait biomechanics, electromyography, and corticomotor excitability.

**Results:** Ten participants were recruited. For some patients, baseline gait assessments could not be completed because of limited walking ability. Two participants continued rehabilitation with the Atalante overground exoskeleton after 20 sessions, two could not safely undergo three-dimensional gait analysis, and one declined transcranial magnetic stimulation assessment. All remaining assessments were completed. Participants were categorized into two groups according to high or low functional improvement in walking measured with the motor score of the SCIM-III scale.

**Conclusion:** The heterogeneous recovery following SCI highlights the need for complementary measures across multiple domains for objectively characterizing therapy results. Our findings support a longitudinal multimodal approach to characterize recovery during robotic rehabilitation while balancing clinical relevance, feasibility, and resource requirements.

## 1. Introduction

Spinal Cord Injury (SCI) is a neurological condition caused by a damage to the spinal cord that results in an interruption of the connections between the brain and the body segments below the lesion, leading to motor and sensory disability and autonomic disorders^1^. It is estimated that more than 15 million people worldwide live with SCI^2^, with a global incidence of almost 24 new cases per million people per year^3^. Given the substantial loss of independence, risk of serious complications, and high medical costs^2^, SCI poses a significant challenge to global healthcare systems. One of its consequences is limited mobility, which affects not only physical health but also biopsychosocial well-being and quality of life^4^. Physiologically, the lack of mobility increases the risk of cardiovascular disease, reduces aerobic capacity^5^, leads to bladder^4^ and visceral organ dysfunction^6^, and increases fracture risk due to osteoporosis^7^. Psychological well-being is compromised by mobility-related complications, illness-related stigma and dependence-related difficulty facing daily life^4^. As a result, one of the main goals of rehabilitation after SCI is to maximize physical independence, to improve quality of life^4,8^. Specifically, gait training is a priority when planning a rehabilitation program^4,5,8,9^.

Several factors, such as early rehabilitation initiation^5,10^, training intensity^8^ and movement repetition^11^, can significantly improve gait quality and functionality during gait rehabilitation. These principles have been progressively incorporated into clinical practice through the adoption of Robotic-Assisted Gait Training (RAGT). Among the available devices, Lokomat® has emerged as one of the most studied and applied devices, particularly in SCI rehabilitation^12–14^. Studies have demonstrated that RAGT improves gait recovery in terms of functionality^10,12,13^, strength^10,12,15^, endurance^10,12^, cardiorespiratory function^8,10,16,17^, bone mineral density^10,16^, and level of independence^5,15^ when combined with conventional therapy compared to conventional therapy alone. It has also been shown to increase ambulation efficiency and safety, while enhancing confidence and boosting motivation during early rehabilitation stages, thereby helping alleviate anxiety and depression^13,18^.

Longitudinal studies on RAGT for SCI typically relied on single or a combination of gold-standard clinical scales^11,12,19–21^. However, these measures often fail to characterize motor function or elucidate mechanisms underlying performance changes^22^. Consequently, there is a lack of quantitative evidence regarding the effects of RAGT in individuals with SCI^23^. To address these limitations, researchers are currently using data-driven approaches including sensor metrics (instrumented 3D gait analysis and electromyographic) for objective assessments^24,25^. However, although neuroplasticity is known to play a central role in the recovery of walking function^21^ and is essential for understanding the neural mechanisms underlying functional improvement, most current data-driven approaches remain focused on biomechanical parameters. Consequently, neuroplastic and neuromodulatory processes are often neglected, and only a limited number of longitudinal studies have incorporated neurophysiological assessments alongside biomechanical assessments^26^.

Experts advocate a multimodal approach integrating clinical, biomechanical and neural domains to better understand gait dysfunction and recovery factors, which can support the development of computational models for personalized rehabilitation^27^. Biomechanics provides insight into kinematics and kinetics, and compensatory movement strategies; electromyography characterizes motor control and muscle synergies; corticomotor excitability reflects central-peripheral communications; and force measurements yield data on muscle function and mechanical outputs. These changes are rarely captured by traditional scales due to low granularity, ceiling effects, and inter-rater variability, further proving the value of quantitative assessments. Moreover, a multimodal approach enables robust computational models^27^ and provides a framework that might help clinicians interpret gait improvements, clarifying whether changes reflect neural recovery, biomechanical compensation, or maladaptive strategies. In SCI, some studies characterize or predict recovery process^28,29^ or predict gait recovery^30,31^ using linear regression, machine-learning classifiers, clustering techniques, or deep-learning. However, data-driven research typically relies on clinical data^30,31^, or cross-sectional data from single wearables^28,29^. The absence of a longitudinal, multimodal dataset for assessing gait recovery after SCI that could serve as a basis for more complex computational models is likely missing due to several challenges: (1) the time required for assessments, generally constrained by the demands of busy centers and requiring coordination among physical therapists, patients, and engineers; (2) the high cost of devices used for objective measurements; and (3) the difficulty of processing many variables and determining which are clinically relevant for inclusion in computational models.

To address these limitations, this study presents the first longitudinal, multimodal data-driven characterization of recovery after SCI during RAGT. The objective is to provide proof of concept for the value of integrating multimodal measurements to achieve a comprehensive understanding of the mechanisms underlying recovery during robotic rehabilitation. Given the study’s complexity and replication challenges, we focus on identifying methodologies that illustrate the need for multimodal integration in SCI characterization, to be validated in future studies with larger sample sizes. Overall, this research provides a basis for developing clinically relevant, standardized databases to characterize recovery trajectories of individuals with SCI.

Therefore, the first objective of this study is to identify the metrics with the greatest clinical relevance for assessing rehabilitation effectiveness, operationalized as participants’ ability to walk independently after training. We hypothesize that the most informative metrics will originate from all measurement domains rather than from any single domain alone.

The second objective of this study is to investigate the relationships between changes observed across different measurement domains during the recovery process. By doing so, we seek to determine whether these relationships offer a more comprehensive representation of patients’ overall status than clinical scales alone and to identify potential redundancies in the assessment protocol. We hypothesize that the integration of multimodal metrics will provide a more comprehensive characterization of the recovery process and its underlying mechanisms. Furthermore, we expect that this approach will help identify opportunities to streamline the assessment protocol, enabling more efficient and clinically practical evaluations.

## 2. Methods

### 2.1 Recruitment

Participants were recruited from among patients admitted to the National Hospital for Paraplegics (Toledo, Spain). The study adhered to the ethical principles outlined in the *Declaration of Helsinki: Ethical Principles for Medical Research Involving Human Participants* and received approval from the Ethical Committee of the Toledo University Hospital Complex on April 26, 2023 (Certificate No. 1008). The protocol was registered at ClinicalTrials.gov (registration number: NCT07440459). Additional details are included in Supplementary Material Section 1.

### 2.2 Intervention

The protocol (Figure 1), comprised 40 rehabilitation sessions per participant. An initial session was conducted to collect demographic, anthropometric, and clinical data. Each rehabilitation session lasted 1 hour and included at least 30 minutes of Lokomat training. Sessions were conducted 5 times per week for 8 weeks. Lokomat parameters followed the protocol detailed in Supplementary Material Section 2.

**Figure 1.**
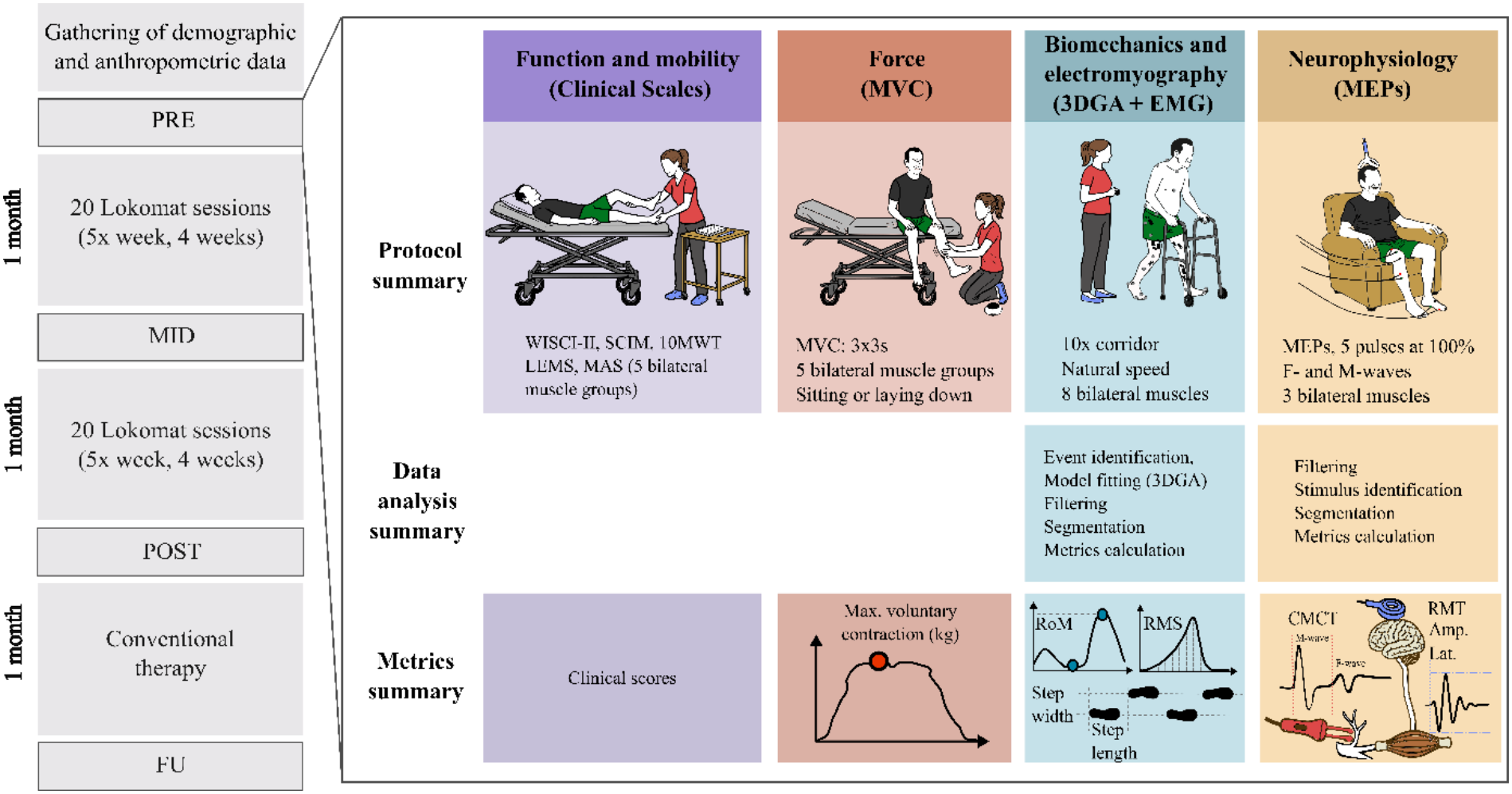
Schematic representation of the study protocol, data analysis and metrics. Assessments conducted at PRE were repeated at MID, POST, and FU. PRE, assessment before starting therapy; MID, assessment after completing half of the sessions; POST, assessment after last session; FU, assessment of Follow Up one month after completing therapy; WISCI-II, Walk Index for Spinal Cord Injury-II; SCIM, Spinal Cord Independence Measure; 10MWT, 10 Meter Walk Test; MAS, Modified Ashworth Scale; MVC, Maximum Voluntary Contraction; 3DGA, three Dimensional Gait Analysis; EMG, electromyography; MEPs, Motor Evoked Potentials; RoM, Range of Motion; RMS, Root Mean Square; CMCT, Central Motor Conduction Time; RMT, Resting Motor Thershold.

**Figure 2.**
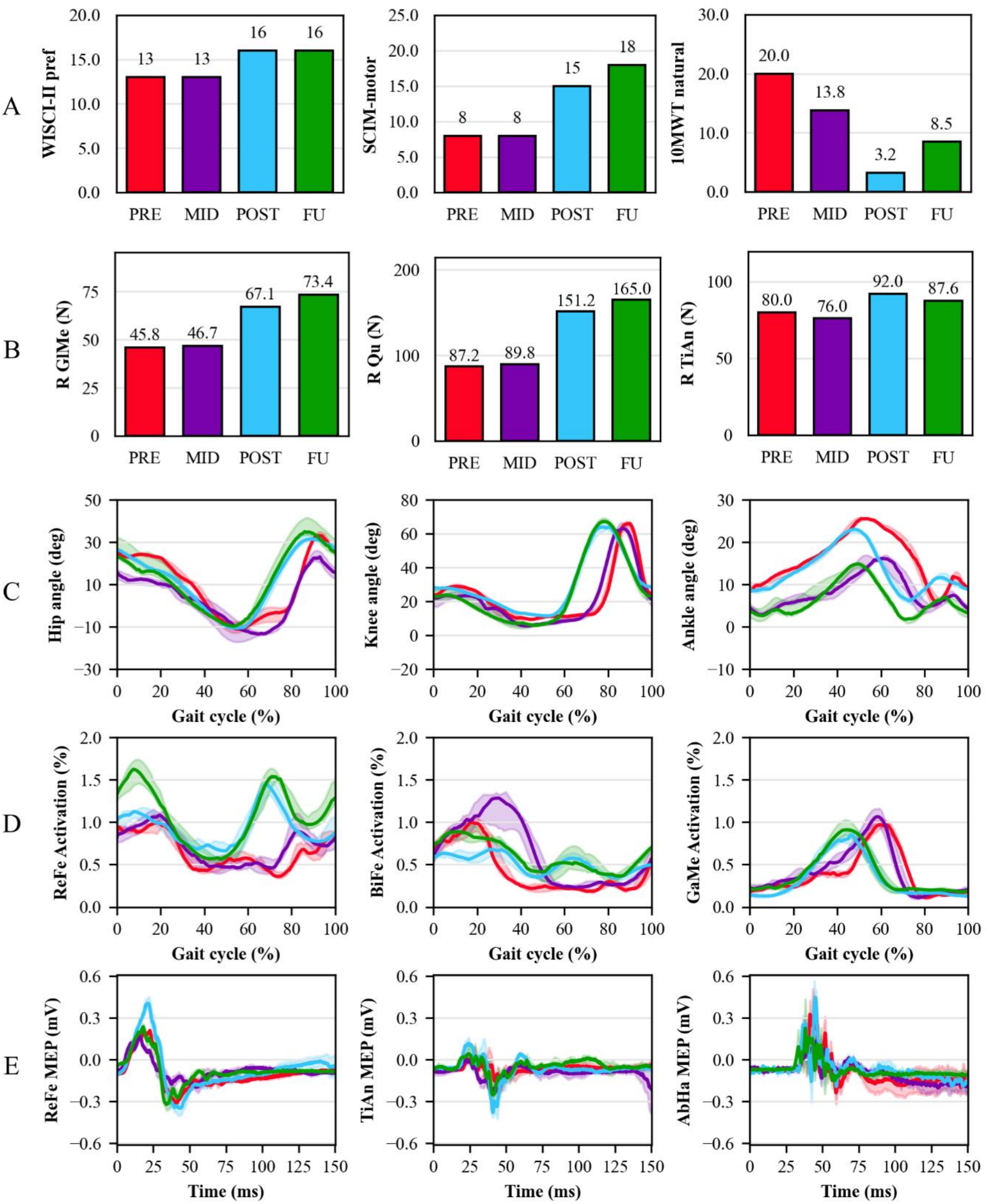
Results obtained for participant S06 across all assessment domains. (A) Outcomes from three representative clinical scales. (B) Maximum voluntary contraction results for three representative muscles. (C) Kinematic profiles of the hip, knee, and ankle joints. (D) Electromyographic activity patterns of three representative muscles. (E) Motor evoked potentials (MEPs) recorded at 100 % intensity.

### 2.4 Assessments

Assessments were carried out by the same evaluator before the start of the therapy (PRE), when the patient had completed half of the sessions (MID), right after the last session (POST) and one month after completing the therapy (follow up, FU), as shown in Figure 1.

#### 2.4.1 Functional and mobility domain

The Walk Index for Spinal Cord Injury (WISCI II) was assessed through gait observation and consultation with the treating physiotherapist, who confirmed the score^32^. The 10-Meter Walk Test (10MWT) and Timed Up-and-Go (TUG) test were performed using participants’ usual footwear and required assistive devices or orthoses, with time measured manually using a stopwatch. For the 10MWT, participants walked along a 10-meter corridor at a comfortable self-selected speed, with timing over the central 6-meters^33,34^. For the TUG, participants stood up from a chair, walked around a cone positioned 3-meters away, and return to sit down^34^. The Spinal Cord Independence Measure version III (SCIM III) scale was also administered by the therapist following an interview. Total score ranged from 0 to 100 points, with higher scores indicating greater functional independence^35,36^. Two additional scales, the Modified Ashworth Scale (MAS) and the Lower Extremity Motor Score (LEMS) were also administered (Supplementary material Section 3.1).

#### 2.4.2 Force domain

Force was assessed with a Maximum Voluntary Contraction (MVC) test^37^. The force generated against resistance was measured in Newtons using a MicroFET 2 Digital Handheld wireless dynamometer (Hoggan Scientific LLC., USA). Five muscle groups were evaluated: Quadriceps (Qu) for knee extension, Hamstrings (Ha) for knee flexion, Tibialis Anterior (TiAn) for ankle dorsiflexion, Triceps Surae (TrSu) for ankle plantar flexion, and Gluteus Medius (GlMe) for hip abduction. The resistance point was located at the most distal part of the involved segment, and its distance from the joint center was recorded for consistent repositioning across sessions. To assess knee extension and flexion strength, participants sat at the edge of a treatment table with their thighs fully supported and lower legs hanging freely. Participants could hold the table for stability. For hip abduction, ankle dorsiflexion, and plantarflexion, participants were positioned supine, with a pillow under the knee during dorsiflexion to minimize compensatory movements^37^. Each contraction was held for 3-5 seconds with three repetitions per movement and a 1-min rest between repetitions.

#### 2.4.3 Biomechanical domain

A standard three-dimensional gait analysis (3DGA) was carried out. Kinematic and kinetic signals were recorded using Vicon motion capture system (Vicon Motion System LTD, UK) with eight Vicon Vero 2.2 cameras and two Kistler 928B force platforms (Kistler Ibérica S.L., Barcelona, Spain), with data acquisition managed through Nexus 2.10.3 software. Participants were asked to walk between 5 and 12 times in a 10-meter corridor with passive markers attached according to the Plug-In-Gait Full-Body-Ai model^38^, excluding head, upper-arm and forearm markers. In addition, eight extra markers were placed bilaterally on the lower limbs at the greater trochanters, fifth metatarsophalangeal joints, third-toe tips, and medial malleoli. A custom force-platform-compatible walker was developed for participants requiring walking assistance, with a greater width than standard walkers to avoid interference with force plate measurements. Unless an orthosis was required, participants walked barefoot.

#### 2.4.4 Electromyographical domain

Electromyography (EMG) was recorded simultaneously with 3DGA using the Cometa system (Cometa S.r.l. Milan, Italy) integrated into the Nexus software via an analog connection. EMG activity was recorded bilaterally from eight lower-limb muscles: Gluteus Medius (GlMe), Rectus Femoris (ReFe), Vastus Lateralis (VaLa), Semitendinosus (SeTe), Biceps Femoris (BiFe), Tibialis Anterior (TiAn), Gastrocnemius Medialis (GaMe), and Soleus (Sol). Eight pico and eight nano Cometa sensors were placed according to SENIAM guidelines^39^.

#### 2.4.5 Neurophysiological domain

A neurophysiological evaluation was carried out using the Magstim 200 stimulator with a Magstim Double Cone Coil (Magstim, Whitland, United Kingdom). Signals were recorded from the ReFe, TiAn, and Abductor Hallucis (AbHa) muscles of both limbs using a g.USBamp biosignal amplifier (g.tec medical engineering GmbH, Edlinger, Austria).

As a main neurophysiological signal, we recorded motor evoked potentials (MEPs) by stimulating three times at 100% of the maximum intensity of the device. Additional neurophysiological metrics such as the resting motor threshold (RMT), the Central Motor Conduction Time (CMCT) and signals such as M- and F-waves were also recorded. Details are included in Supplementary material Section 3.2.

### 2.5 Data processing and statistical analysis

Data processing was performed using custom Matlab and Python routines designed specifically for each assessed domain. For 3DGA, we designed a custom OpenSim workflow (Figure S1). Subsequently, statistical analyses were conducted. A detailed description of these analyses is provided in Supplementary Material Sections 4 and 5.

## 3. Results

### 3.1 Participant demographics

Ten participants completed the study (Table 1). Additional details about their evolution are included in Supplementary Material Section 6.

**Table 1.** Clinical baseline data of recruited patients.

| **Participants** | **S01** | **S02** | **S03** | **S04** | **S05** | **S06** | **S07** | **S08** | **S09** | **S10** |
|---|---|---|---|---|---|---|---|---|---|---|
| **Level of Injury** | T8 | C5 | T1 | T4 | T2 | T12 | C7 | C5 | T5 | T7 |
| **AIS** | C | C | C | D | C | C | D | D | C | D |
| **WISCI II (Baseline)** | 0 | 0 | 3 | 4 | 9 | 13 | 3 | 4 | 4 | 4 |
| **Time since injury (months)** | 8 | 4 | 4 | 2 | 7 | 5 | 4 | 3 | 2 | 4 |
| **Etiology** | NT | T | NT | NT | NT | T | T | T | NT | NT |
| **Group<br>(low, high)** | low | low | low | low | low | high | high | high | high | high |

*Abbreviations: AIS, ASIA Impairment Scale; WISCI II, Walking Index for Spinal Cord Injury; T, Traumatic; NT, Non-Traumatic.*

### 3.2 Classifying functional improvements

Participant classification, based on the SCIM-III motor improvement from PRE to POST, is detailed in Supplementary Material Section 5. Figure 3 illustrates the results of a representative participant from the high-gain group (S06). The findings indicate a clear improvement in functional outcomes, characterized by more independent gait, enhanced motor performance, and increased walking speed. MVC measurements revealed increased activation in GlMe and Qu, with more subtle changes observed at the TiAn. 3DGA showed a comparable ROM between assessments but improved temporal parameters. EMG patterns demonstrated increased ReFe activity during the swing phase, consistent with improved limb advancement, alongside reduced BiFe activation. MEPs did not exhibit appreciable changes in latency or amplitude overall, except for an increase in ReFe amplitude in the POST assessment.

**Figure 3.**
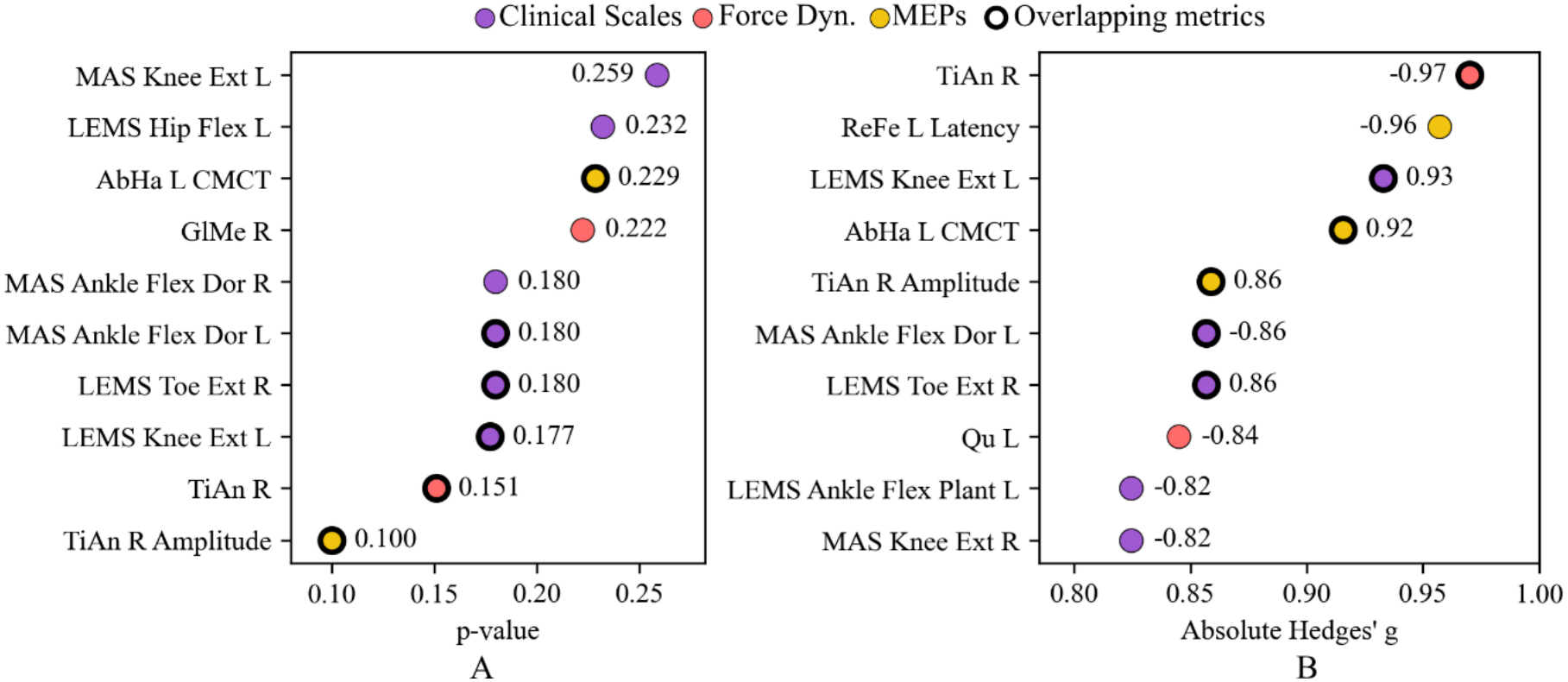
A. Top 10 metrics ranked by −log10(p-value) between high-gain and low-gain groups. B. Top 10 metrics ranked by absolute Hedges’ g between high-gain and low-gain groups. Black thick markers border highlight the overlapping metrics: the metrics that appear in both A and B.

The most relevant metrics obtained to classify participants into high- or low-gain are shown in **¡Error! No se encuentra el origen de la referencia.**. No statistically significant differences between groups were observed, as all p-values were higher than 0.05 (**¡Error! No se encuentra el origen de la referencia.**A**¡Error! No se encuentra el origen de la referencia.**). The smallest p-values were observed for right TiAn MEPs amplitude (p=0.100), right TiAn force (p=0.151), and LEMS left knee extension (p=0.177). The effect size analysis revealed consistent differences between groups (**¡Error! No se encuentra el origen de la referencia.**B): ten metrics exhibited large effect sizes ^40^ (|Hedges’ g|≥0.8, from 0.80 to 0.96). The largest effect size was observed for the right TiAn force (g=0.97, p=0.151), the mean latency of the left ReFe MEP (g=-0.96), and LEMS left knee extension (g=0.93, p=0.177). Additional metrics included the left AbHa CMCT (g=0.92, p=0.229), the mean amplitude of the right TiAn MEP (g=0.86), the MAS score of the left ankle dorsiflexion (g=-0.86, p=0.180), and the LEMS score of the right toe extensors (g=0.86, p=0.180). Six variables overlap with the subset of metrics showing the ten smallest p-values. The distribution of the ten most relevant metrics is included in Supplementary Material Section 7 (Figure S2).

### 3.3 Multimodal analysis of participants with high gain

Figure 4 displays the numerical results obtained by participants in the high-gain group. Additional results and a color-coded summary of results are included in Supplementary Material Section 8 (Figure S3 and Figure S4). All numerical results are included in the Supplementary Table.

**Figure 4.**
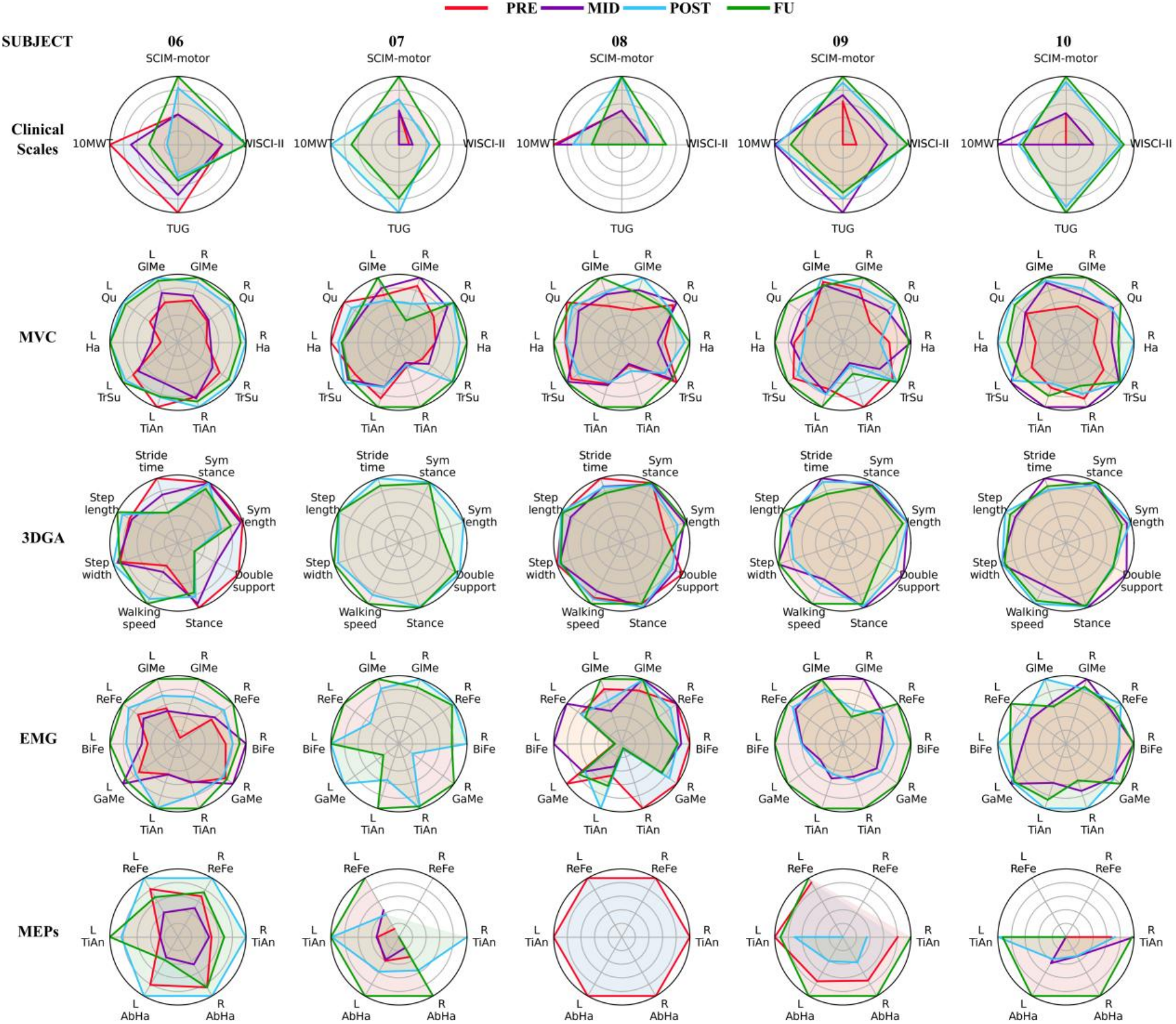
Radar plots of the main metrics results of the participants in the high-gain group.

#### 3.3.1 Functional and mobility domain

Across the clinical scales, all participants exhibited a general trend toward functional improvement throughout the treatment period. These gains were largely maintained at FU. Figure 4 shows that S07, S09, and S10 participants were unable to complete the 10MWT and TUG assessments at PRE because they could not walk independently and safely. However, all participants successfully completed these assessments at POST and FU. 10MWT and TUG scores generally decreased: gait speed increased by 58%, 30%, 56%, 23% respectively for participants from S06 to S09 from the first session to the last session, and TUG time decreased by 47%, 21% and 29% for S06, S07 and S09, respectively. S08 was unable to perform the TUG test, as the participant could not stand up from the chair without assistance to initiate the assessment. S10 only carried out the 10MWT and the TUG at POST and FU, and speed decreased between these two sessions by 36%. Regarding SCIM-motor subscale and WISCI-II, all participants showed significant functional gains, from 54% (WISCI-II of S06 which increased from 13 to 20) to 375% (WISCI-II of S09 which increased from 4 to 19). From POST to FU, most subjects kept improving walking speed (S07, S08 and S09) and some also improved WISCI-II scores (S07 and S08). LEMS results are summarized in Supplementary material Section 8.1.

#### 3.3.2 Force domain

All participants generally showed an increase in force production from PRE to FU (Figure 4). The minimal mean change was observed for L TrSu (inter-subject mean increase of +17.9%), whereas the biggest change was observed for R Ha (inter-subject increase of +78.7%). Additional results are included in Supplementary material Section 8.2.

#### 3.3.3 Biomechanical domain

Some subjects were unable to complete the initial 3DGA assessments (S07, S09 and S10), but all participants were able to walk at the end of the treatment period and during follow-up. When considering mean (SD) inter-subject changes from the first available session to FU, stride time decreased by -24.6% (16.8%), step width by -0.5% (4.7%), stance phase by -6.3% (10.0%), double support time by -34.8% (24.7%), step length symmetry by –4.1% (33.1%), and stance phase symmetry by -1.4% (5.5%). On the other hand, step length increased by +17.3% for two participants. Walking speed increased by +54.9% (53.0%). Additional numerical results are included in Supplementary material Section 8.3.

#### 3.3.4 Electromyography domain

EMG RMS suggests an overall improvement across all participants. When considering mean (SD) inter-subject changes from the first available session to FU, the main changes were observed for the L TiAn, with a mean increase of 71.0% (33.0%), and for R TrSu, with a mean increase of 71.9% (133.5%). High standard deviations were observed for several muscles due to inter-subject variability. Additional results are included in Supplementary material Section 8.4.

#### 3.3.5 Neurophysiological domain

Overall, MEP amplitude increased by more than 100%; however, substantial inter-subject variability in MEP amplitude was observed. Subject S06 was the only participant for whom MEPs were observed in all evaluated muscles, although clinically relevant changes were observed only in the L TiAn (+275% increase in amplitude). For the remaining participants, MEPs were rarely detected in the L ReFe and R ReFe. In contrast, MEPs were observed in most participants for the TiAn and AbHa, with amplitudes generally increasing throughout the rehabilitation period: L TiAn (+129 ± 139%), L AbHa (+178 ± 282%), R TiAn (+35 ± 11%), and R AbHa (+110 ± 107%). Additional results and complementary metrics are provided in Supplementary Material Section 8.5.

## Discussion

To our knowledge, this study is a first attempt to provide a longitudinal multimodal assessment of robotic rehabilitation following SCI, integrating metrics from five distinct domains. The cohort included 10 participants with incomplete SCI, a meaningful sample size considering the challenges associated with both data acquisition and analysis. Data collection required multiple sensing systems and specialized personnel, whereas each assessment domain necessitated dedicated signal processing pipelines and metric extraction methodologies. Therefore, our dataset is highly significant, with a great potential to advance the understanding of the recovery mechanisms during robotic rehabilitation after SCI.

The primary aims of this work were to: (1) identify clinically-relevant metrics capable of capturing the effectiveness of the rehabilitation process, and (2) investigate how changes across different domains interact over the course of recovery. Both objectives were successfully achieved. We identified informative metrics enabling classification of participants by functional gains. As hypothesized, these metrics spanned multiple domains, reinforcing the value of multimodal data acquisition^27^. Although no classification model was developed due to small sample size and high inter-subject variability, our results align with recommendations advocating for comprehensive, multimodal assessment strategies^41^. Moreover, the marked inter-subject variability in our cohort is an inherent characteristic of neurological populations, underscoring the need for individualized interpretation of rehabilitation outcomes in SCI^42^.

Examining the individual trajectories of participants with greatest functional improvements^43^, we observed a robust recovery across multiple domains, including clinical, spatiotemporal, kinematic, force, and motor-evoked potential measures. This suggests that functional recovery reflects broader motor system reorganization rather than isolated gains in a single clinical test^41^. Some participants improved across all domains except corticomotor excitability, whereas others showed marked MEP amplitude gains with minimal changes in 3DGA parameters. Thus, although clinical outcomes captured an overall improvement, multimodal assessment provided insight into distinct neurophysiological and biomechanical mechanisms underlying individual recovery. This is consistent with analysis of a subset of these participants (S06, S07, S09 and S10) in a previous study^44^, which demonstrated that even participants with similar global improvements followed distinct rehabilitation trajectories in a bidimensional space. Although direct comparisons are challenging, given the limited longitudinal studies investigating walking recovery after SCI using objective assessments, our observations are consistent with previous results showing rehabilitation-induced improvements in muscle activation patterns^25^, corticospinal excitability^45^, and spatiotemporal gait parameters^46,47^. In our study, some participants lacked sustained improvement from POST to FU. This indicates short-term gains may not translate into lasting recovery and underscores the importance of periodic reassessment and continued intensive, task-specific rehabilitation after discharge^48,49^.

While the present study employed a diverse set of metrics to characterize gait rehabilitation, other potentially informative measures were not included. Metric selection was based on evidence from the literature, prioritizing clinical relevance, broad use within the field, and interpretability. The EMG analysis was limited to a subset of metrics, although additional EMG measures may offer complementary information ^50^. Likewise, 3DGA focused on kinematic and spatiotemporal variables, excluding specific balance, stability, or kinetic metrics to limit dimensionality and facilitate interpretation. Some metrics appeared more informative than others. TiAn and Qu muscles played a relevant role in distinguishing treatment success, reflected by larger effect sizes and lower p-values. These findings are supported by previous studies reporting increased TiAn MEPs during SCI recovery, alongside improvements in LEMS, 10MWT performance, gait speed^45,51^, and dorsiflexion and knee extension torques^52,53^, all of which may contribute to improved walking function^54^. Regarding MEPs, metrics such as RMT or CMCT were less informative than amplitude. These findings are consistent with previous studies demonstrating that MEP amplitude is a sensitive neurophysiological marker following SCI, being closely associated with injury severity and responsive to changes throughout the recovery process. In contrast, other biomarkers appear to exhibit lower sensitivity to longitudinal changes^45,55^. Regarding 3DGA, researchers have condensed multi-joint kinematic information into single interpretable metrics. The Gait Deviation Index^56^ acts as a global descriptor of 3DGA-derived kinematic impairments and could replace joint-angles metrics in future studies. Future investigations with larger cohorts may benefit from incorporating additional biomechanical and neurophysiological variables.

Our study demonstrated that, although 3DGA and EMG assessments provide valuable insights into gait recovery^57^, their application is limited to participants who are unable to walk independently. This finding highlights an important practical limitation of these techniques. In contrast, complementary approaches such as dynamometry and MEP assessments represent feasible alternatives that can be applied across a broader range of functional abilities. Our results suggest that these measures are at least as informative as traditional clinical scales, consistent with previous findings^58^.

Although our results highlight the value of multimodal assessment in characterizing SCI recovery, the high degree of participant variability and the limited sample size prevented the identification of a reduced metric set that could substitute the full protocol. Recruitment was challenging due to its dependence on hospital admissions, eligibility criteria, and Lokomat prescription. Moreover, the protocol is time-consuming and resource-intensive, limiting its applicability in routine clinical practice.

Future studies with larger cohorts could provide additional insights of the most informative metrics and determine whether the protocol can be simplified while preserving its sensitivity and clinical utility. Given the numerous metrics, future work should apply statistical approaches to reduce dimensionality by identifying redundant measures and exploiting correlations^25^. This optimization would reduce costs and time, facilitating the recruitment and evaluation of larger cohorts. A feasible protocol could improve reproducibility and allow the development of multicenter studies, essential to confirm our results. Furthermore, the multimodal framework is not specific to RAGT and could apply to other interventions, such as functional electrical stimulation, or conventional gait therapy. Developing standardized multicenter datasets could facilitate robust statistical and computational gait recovery models, which is a long-term goal of our research. Combining the reduced protocol with existing clinical and wearable-sensor data^28–31^ to integrate longitudinal biomechanical and neurophysiological measures may help explain individual recovery differences and support personalized rehabilitation.

In conclusion, our results support the use of a longitudinal multimodal approach to characterize gait recovery during robotic rehabilitation after SCI. The observed findings suggest that different metrics provide complementary information regarding recovery, emphasizing the importance of integrating neurophysiological, biomechanical, and functional assessments to obtain a more comprehensive understanding of the gait rehabilitation process^41^. Although additional studies are needed to validate and refine this approach, our results enable a more comprehensive characterization of individual recovery trajectories and facilitate the design of more personalized and targeted rehabilitation interventions.

## Data Availability

All data produced in the present study are available upon reasonable request to the authors

## Declaration of Conflicting Interest

The authors declare no potential conflicts of interest related to the research, authorship, and/or publication of this article.

## Funding

This work was supported by Grants PID2021-123657OB-C31 and PID2021-123657OB-C33, co-funded by MCIN/AEI/10.13039/501100011033/ and by the European Regional Development Fund “ERDF A way to make Europe”. The work was also supported by Grant PID2024-157280OB-C31 funded by MCIN/AEI /10.13039/501100011033/.

## Acknowledgements

The authors gratefully acknowledge all participants for their valuable contribution to this study and to advancing our understanding of recovery following spinal cord injury.

## Notes

### Competing Interest Statement

The authors have declared no competing interest.

### Clinical Trial

NCT07440459

### Author Declarations

Ethical Committee of the Toledo University Hospital Complex on April 26, 2023 (Certificate No. 1008)

## References

1. Tian T, Zhang S, Yang M. Recent progress and challenges in the treatment of spinal cord injury. Protein Cell. Oxford University Press. 2023;14(9):635–652. doi:10.1093/procel/pwad003

2. World Health Organization. Spinal Cord Injury, key facts and overview. WHO. April 16, 2024. Accessed June 9, 2026. https://www.who.int/news-room/fact-sheets/detail/spinal-cord-injury

3. Lu Y, Shang Z, Zhang W, et al. Global incidence and characteristics of spinal cord injury since 2000–2021: a systematic review and meta-analysis. BMC Med. 2024;22(1). doi:10.1186/s12916-024-03514-9

4. Pan H, Ding M, Yang Y, Zhang J, Zhu L, Wei Q. Rehabilitation Priorities and Employment Reintegration Among Individuals with Spinal Cord Injury Receiving Home-Based Care: A National Cross-Sectional Survey of Functional and Social Determinants. Patient Preference and Adherence. 2025;19:3125–3144. doi:10.2147/PPA.S535765

5. Alashram AR, Annino G, Padua E. Robot-assisted gait training in individuals with spinal cord injury: A systematic review for the clinical effectiveness of Lokomat. Journal of Clinical Neuroscience. Churchill Livingstone. 2021;91:260–269. doi:10.1016/j.jocn.2021.07.019

6. Zhang Z, Huang W. Exoskeleton Robot Gait Training and Its Impact on the Gut Microbiota-Brain Axis in Incomplete Spinal Cord Injury Patients: A Narrative Review of Rehabilitation Mechanisms. Published online 2025. doi:10.2147/JMDH.S543841

7. Rahmani A, Weichelt U, Jahn D, et al. Beyond the initial impact: a systematic review of post-traumatic bone loss and its mechanisms. Osteoporosis International. Springer Science and Business Media Deutschland GmbH. Preprint posted online 2025. doi:10.1007/s00198-025-07716-6

8. Lee KE, Jeoung B. An analysis of the effectiveness of rehabilitation protocols for patients with spinal cord injury: A systematic review. Journal of Public Health 2023 33:7. 2023;33(7):1461–1470. doi:10.1007/S10389-023-02115-9

9. Ditunno PL, Patrick M, Stineman M, Ditunno JF. Who wants to walk? Preferences for recovery after SCI: A longitudinal and cross-sectional study. Spinal Cord. 2008;46(7):500–506. doi:10.1038/sj.sc.3102172

10. Schwartz I, Sajina A, Neeb M, Fisher I, Katz-Luerer M, Meiner Z. Locomotor training using a robotic device in patients with subacute spinal cord injury. Spinal Cord. 2011;49(10):1062–1067. doi:10.1038/sc.2011.59

11. Yildirim MA, Öneş K, Gökşenoğlu G. Early term effects of robotic assisted gait training on ambulation and functional capacity in patients with spinal cord injury. Turk J Med Sci. 2019;49(3):838–843. doi:10.3906/SAG-1809-7

12. Alcobendas-Maestro M, Esclarín-Ruz A, Casado-López RM, et al. Lokomat Robotic-Assisted Versus Overground Training Within 3 to 6 Months of Incomplete Spinal Cord Lesion: Randomized Controlled Trial. Neurorehabil Neural Repair. 2012;26(9):1058–1063. doi:10.1177/1545968312448232

13. Amira A S. Effect of Robotic Assisted Gait Training on functional and psychological improvement in patients with Incomplete Spinal Cord Injury. J Nov Physiother Phys Rehabil. Published online August 23, 2017:083–086. doi:10.17352/2455-5487.000053

14. Winchester P, McColl R, Querry R, et al. Changes in supraspinal activation patterns following robotic locomotor therapy in motor-incomplete spinal cord injury. Neurorehabil Neural Repair. 2005;19(4):313–324. doi:10.1177/1545968305281515

15. Midik M, Paker N, Buǧdayci D, Midik AC. Effects of robot-assisted gait training on lower extremity strength, functional independence, and walking function in men with incomplete traumatic spinal cord injury. Turk J Phys Med Rehabil. 2020;66(1):54–59. doi:10.5606/TFTRD.2020.3316

16. Gupta A, Prakash N, Honavar P. Gait Training with Robotic Exoskeleton Assisted Rehabilitation System in Patients with Incomplete Traumatic and Non-Traumatic Spinal Cord Injury: A Pilot Study and Review of Literature. Ann Indian Acad Neurol. 2022;26(Suppl 1):S26. doi:10.4103/AIAN.AIAN_1075_21

17. Cheung EYY, Yu KKK, Kwan RLC, Ng CKM, Chau RMW, Cheing GLY. Effect of EMG-biofeedback robotic-assisted body weight supported treadmill training on walking ability and cardiopulmonary function on people with subacute spinal cord injuries – a randomized controlled trial. BMC Neurol. 2019;19(1):140. doi:10.1186/S12883-019-1361-Z

18. Yang FA, Chen SC, Chiu JF, et al. Body weight-supported gait training for patients with spinal cord injury: a network meta-analysis of randomised controlled trials. Sci Rep. 2022;12(1):19262. doi:10.1038/S41598-022-23873-8

19. Esclarín-Ruz A, Alcobendas-Maestro M, Casado-Lopez R, et al. A comparison of robotic walking therapy and conventional walking therapy in individuals with upper versus lower motor neuron lesions: A randomized controlled trial. Arch Phys Med Rehabil. 2014;95(6):1023–1031. doi:10.1016/j.apmr.2013.12.017

20. Gil-Agudo Á, Megía-García Á, Pons JL, et al. Exoskeleton-based training improves walking independence in incomplete spinal cord injury patients: results from a randomized controlled trial. J Neuroeng Rehabil. 2023;20(1). doi:10.1186/S12984-023-01158-Z

21. Duffell LD, Brown GL, Mirbagheri MM. Interventions to Reduce Spasticity and Improve Function in People with Chronic Incomplete Spinal Cord Injury. Neurorehabil Neural Repair. 2015;29(6):566–576. doi:10.1177/1545968314558601

22. Bolliger M, Blight AR, Field-Fote EC, et al. Lower extremity outcome measures: considerations for clinical trials in spinal cord injury. Spinal Cord. 2018;56(7):628. doi:10.1038/S41393-018-0097-8

23. Suhalka A, da Silva Areas FZ, Meza F, et al. Dosing overground robotic gait training after spinal cord injury: a randomized clinical trial protocol. Trials. 2024;25(1). doi:10.1186/S13063-024-08503-0

24. Watanabe H, Marushima A, Kawamoto H, et al. Clinical Notes Intensive Gait Treatment Using a Robot Suit Hybrid Assistive Limb in Acute Spinal Cord Infarction: Report of Two Cases. J Spinal Cord Med. 2019;42:395–401. doi:10.1080/10790268.2017.1372059

25. Korczyński B, Frasuńska J, Poświata A, Siemianowicz A, Mikulski M, Tarnacka B. Surface electromyography vs clinical outcome measures after robot-assisted gait training in patients with spinal cord injury after post-acute phase of rehabilitation. Ann Agric Environ Med. 2024;31(4):599–608. doi:10.26444/AAEM/189609

26. Comino-Suárez N, Moreno JC, Megía-García Á, et al. Transcutaneous spinal cord stimulation combined with robotic-assisted body weight-supported treadmill training enhances motor score and gait recovery in incomplete spinal cord injury: a double-blind randomized controlled clinical trial. J Neuroeng Rehabil. 2025;22(1). doi:10.1186/S12984-025-01545-8

27. Kesar T. The Effects of Stroke and Stroke Gait Rehabilitation on Behavioral and Neurophysiological Outcomes: Challenges and Opportunities for Future Research. Dela J Public Health. 2023;9(3):76. doi:10.32481/DJPH.2023.08.013

28. Werner C, Gönel M, Lerch I, Curt A, Demkó L. Data-driven characterization of walking after a spinal cord injury using inertial sensors. J Neuroeng Rehabil. 2023;20(1). doi:10.1186/S12984-023-01178-9

29. Ilies AB, Cheregi C, Thowayeb HH, Wendt JR, Horgos MS, Lazar L. Lokomat-Assisted Robotic Rehabilitation in Spinal Cord Injury: A Biomechanical and Machine Learning Evaluation of Functional Symmetry and Predictive Factors. Bioengineering (Basel). 2025;12(7). doi:10.3390/BIOENGINEERING12070752

30. Yoo HJ, Lee KS, Koo B, Yong CW, Kim CW. Deep Learning-Based Prediction Model for Gait Recovery after a Spinal Cord Injury. Diagnostics 2024, Vol 14, Page 579. 2024;14(6):579. doi:10.3390/DIAGNOSTICS14060579

31. van Dijsseldonk RB, Rijken H, van Nes IJW, van de Meent H, Keijsers NLW. Predictors of exoskeleton motor learning in spinal cord injured patients. Disabil Rehabil. 2021;43(14):1982–1988. doi:10.1080/09638288.2019.1689578

32. Ditunno JF, Ditunno PL, Scivoletto G, et al. The Walking Index for Spinal Cord Injury (WISCI/WISCI II): nature, metric properties, use and misuse. Spinal Cord 2013 51:5. 2013;51(5):346–355. doi:10.1038/sc.2013.9

33. Shirley Ryan AbilityLab. 10-meter Walk Test Core Measur. Shirley Ryan AbilityLab. 2014. Accessed June 9, 2026. https://www.sralab.org/rehabilitation-measures/10-meter-walk-test

34. Van Hedel HJ, Wirz M, Dietz V. Assessing walking ability in subjects with spinal cord injury: Validity and reliability of 3 walking tests. Arch Phys Med Rehabil. 2005;86(2):190–196. doi:10.1016/j.apmr.2004.02.010

35. Itzkovich M, Gelernter I, Biering-Sorensen F, et al. The Spinal Cord Independence Measure (SCIM) version III: reliability and validity in a multi-center international study. Disabil Rehabil. 2007;29(24):1926–1933. doi:10.1080/09638280601046302

36. Zarco-Periñan MJ, Barrera-Chacón MJ, García-Obrero I, Mendez-Ferrer JB, Alarcon LE, Echevarria-Ruiz De Vargas C. Development of the Spanish version of the Spinal Cord Independence Measure version III: cross-cultural adaptation and reliability and validity study. Disabil Rehabil. 2014;36(19):1644–1651. doi:10.3109/09638288.2013.864713

37. Mentiplay BF, Perraton LG, Bower KJ, et al. Assessment of Lower Limb Muscle Strength and Power Using Hand-Held and Fixed Dynamometry: A Reliability and Validity Study. PLoS One. 2015;10. doi:10.1371/journal.pone.0140822

38. Full body modeling with Plug-in Gait - Nexus 2.17 documentation - Vicon Help. Accessed September 22, 2026. https://help.vicon.com/space/Nexus217/350752355/Full+body+modeling+with+Plug-in+Gait#Marker-placement-for-Plug-in-Gait-full-body-model

39. Stegeman DF, Hermens HJ. Standards for suface electromyography: The European project Surface EMG for non-invasive assessment of muscles (SENIAM). Enschede Roessingh Res. Dev. October 2007. Accessed December 12, 2025. https://www.researchgate.net/publication/228486725_Standards_for_suface_electromyography_The_European_project_Surface_EMG_for_non-invasive_assessment_of_muscles_SENIAM

40. Hedges L V. Distribution Theory for Glass’s Estimator of Effect size and Related Estimators. Journal of Educational Statistics. 1981;6(2):107–128. doi:10.3102/10769986006002107

41. Balbinot G, Li G, Wiest MJ, et al. Properties of the surface electromyogram following traumatic spinal cord injury: a scoping review. Journal of NeuroEngineering and Rehabilitation 2021 18:1. 2021;18(1):105-. doi:10.1186/S12984-021-00888-2

42. Gupta S, Jaiswal A, Norman K, et al. Heterogeneity and Its Impact on Rehabilitation Outcomes and Interventions for Community Reintegration in People With Spinal Cord Injuries: An Integrative Review. Top Spinal Cord Inj Rehabil. 2019;25(2):164–185. doi:10.1310/SCI2502-164

43. Niu X, Varoqui D, Kindig M, Mirbagheri MM. Prediction of gait recovery in spinal cord injured individuals trained with robotic gait orthosis. Journal of NeuroEngineering and Rehabilitation 2014 11:1. 2014;11(1):42-. doi:10.1186/1743-0003-11-42

44. Panier M, Sanz-Morère C, Gómez-García J, González-Expósito S, Moreno JC. Paper Unsupervised Analysis of Gait Recovery after Spinal Cord Injury. 2026.

45. Petersen JA, Spiess M, Curt A, Dietz V, Schubert M, EM-SCI Study Group. Spinal Cord Injury: One-Year Evolution of Motor-Evoked Potentials and Recovery of Leg Motor Function in 255 Patients. Neurorehabilitation and Neural Repair. October 2012. doi:10.1177/1545968312438437

46. Van Dijsseldonk RB, De Jong LAF, Groen BE, Van Der Hulst MV, Geurts ACH, Keijsers NLW. Gait stability training in a virtual environment improves gait and dynamic balance capacity in incomplete spinal cord injury patients. Front Neurol. 2018;9(NOV):411121. doi:10.3389/FNEUR.2018.00963/TEXT

47. Nooijen C, Ter Hoeve N, Field-Fote E. Gait quality is improved by locomotor training in individuals with SCI regardless of training approach. J Neuroeng Rehabil. 2009;6(1). doi:10.1186/1743-0003-6-36

48. Derakhshanrad N, Vosoughi F, Yekaninejad MS, Moshayedi P, Saberi H. Functional impact of multidisciplinary outpatient program on patients with chronic complete spinal cord injury. Spinal Cord. 2015;53(12):860–865. doi:10.1038/SC.2015.136

49. Morrison SA, Lorenz D, Eskay CP, Forrest GF, Basso DM. Longitudinal Recovery and Reduced Costs After 120 Sessions of Locomotor Training for Motor Incomplete Spinal Cord Injury. Arch Phys Med Rehabil. 2018;99(3):555–562. doi:10.1016/j.apmr.2017.10.003

50. López-Gómez S, Rodríguez-Fernández A, Cherubini A, et al. Longitudinal evaluation of electromyographic patterns during gait in a stroke survivor throughout 2-month robotic rehabilitation. In: Actas XLIII Congreso Anual de La Sociedad Española de Ingeniería Biomédica (CASEIB 2025). 2025:736–739.

51. Wirth B, Van Hedel HJA, Curt A. Changes in corticospinal function and ankle motor control during recovery from incomplete spinal cord injury. J Neurotrauma. 2008;25(5):467–478. doi:10.1089/NEU.2007.0472;WGROUP:STRING:PUBLICATION

52. Bravo-Esteban E, Taylor J, Aleixandre M, et al. Longitudinal estimation of intramuscular Tibialis Anterior coherence during subacute spinal cord injury: relationship with neurophysiological, functional and clinical outcome measures. J Neuroeng Rehabil. 2017;14(1):58. doi:10.1186/S12984-017-0271-9

53. Jayaraman A, Shah P, Gregory C, et al. Locomotor Training and Muscle Function After Incomplete Spinal Cord Injury: Case Series. J Spinal Cord Med. 2008;31(2):185. doi:10.1080/10790268.2008.11760710

54. DiPiro ND, Holthaus KD, Morgan PJ, et al. Lower Extremity Strength Is Correlated with Walking Function After Incomplete SCI. Top Spinal Cord Inj Rehabil. 2015;21(2):133–139. doi:10.1310/SCI2102-133

55. Leszczyńska K, Huber J. Comparing Parameters of Motor Potentials Recordings Evoked Transcranially with Neuroimaging Results in Patients with Incomplete Spinal Cord Injury: Assessment and Diagnostic Capabilities. Biomedicines. 2023;11(10):2602. doi:10.3390/BIOMEDICINES11102602

56. Herrera-Valenzuela D, Sinovas-Alonso I, Moreno JC, Gil-Agudo Á, del-Ama AJ. Derivation of the Gait Deviation Index for Spinal Cord Injury. Front Bioeng Biotechnol. 2022;10:874074. doi:10.3389/FBIOE.2022.874074/TEXT

57. McGuirk TE, Perry ES, Sihanath WB, Riazati S, Patten C. Feasibility of Markerless Motion Capture for Three-Dimensional Gait Assessment in Community Settings. Front Hum Neurosci. 2022;16. doi:10.3389/FNHUM.2022.867485

58. Hubli M, Kramer JLK, Jutzeler CR, et al. Application of electrophysiological measures in spinal cord injury clinical trials: a narrative review. Spinal Cord. 2019;57(11):909–923. doi:10.1038/S41393-019-0331-Z

