## Supplementary Material for "Multimodal data-driven characterization of the recovery process of individuals with Spinal Cord Injury after robotic-assisted gait training"


#### 1. Recruitment details

Participants were recruited by the study physiotherapist, following prior approval from the responsible rehabilitation physiatrist and according to the following inclusion and exclusion criteria. Inclusion criteria were: (1) diagnosis of SCI; (2) American Spinal Cord Association (ASIA) Impairment Scale (AIS) C-D; neurologic level of the lesion between C5-L1; evolution between 2 and 6 months after SCI (sub-acute SCI); (3) age between 18 and 80 years; (4) ability to follow instructions; (5) ability to provide informed consent; and (6) have been referred to undergo gait rehabilitation treatment with Lokomat® by the reference rehabilitation physician. Individuals were excluded if they had: (1) electronic implanted devices; (2) skull metallic implant; (3) severe spasticity (Ashworth >2); (4) wounds or pressure ulcers that could be in contact with the exoskeleton; (5) joint limitation or arthrodesis in lower limbs; (6) osteoporotic fracture in the last 2 years; (7) surgery in lower limbs in the last 6 months; (8) concomitant cardiac, respiratory, renal, hepatic, oncological, or other significant medical conditions that prevent participation in Lokomat-assisted training sessions; (9) taking oral anticoagulants; (10) pregnancy; (11) history of epilepsy; (12) peripheric nerve injury in lower limbs; and (13) not provide informed consent. Eligible patients were referred by their physicians for gait rehabilitation using the Lokomat system. Before enrolment, participants received comprehensive study information and provided written informed consent.

#### 2. Intervention

During the intervention, Lokomat parameters (walking speed, body weight support and guidance force) were selected by the same physical therapist for all patients, according to the tolerance and comfort of the participant, and the criterion of the therapist who followed the protocols established in the rehabilitation unit of the National Paraplegics Hospital. The body weight support was initially set around 60% of the patients’ weight and adjusted on load tolerance, ensuring a minimum support of 30% of the patients’ weight. The walking speed started at 1 km/h and was gradually increased throughout the sessions until a comfortable speed was reached, with a maximum value of 2.2 km/h. The guidance force was initially set to 100% (full assistance) and was gradually reduced as the patient gained mobility, giving the patients more freedom to exercise their natural gait pattern while ensuring that the device continued to provide a minimum assistance level of 70%.

#### 3. Protocol

##### 3.1 Functional and mobility domain

Apart from the main mobility analysis presented in the manuscript, additional functional and mobility scales were considered, such as the Modified Ashworth Scale (MAS) and the Lower Extremity Motor Score (LEMS), which were assessed in a supine position. For MAS, hip flexors, knee extensors and flexors, ankle dorsiflexors and plantar flexors, extensor of the first toe, and hip adductors were evaluated. Each muscle group was placed in a shortened position and stretched through its range of motion within approximately one second. No more than three repetitions were performed for each gesture to minimize the influence of repeated passive stretching on reflex excitability, including a reduction in stretch-reflex-mediated resistance, that would therefore underestimate the degree of spasticity by altering the muscle’s response[1,2]. For LEMS, motor exam was carried out in key muscles of both lower limbs. Following the ASIA motor exam guide, the evaluation was carried out on hip flexors (Iliopsoas), knee extensors (Quadriceps, Qu), ankle dorsiflexors (Tibialis Anterior, TiAn), long toe extensors (Extensor Hallucis Longus), and ankle plantarflexors (Gastrocnemius Medialis, GaMe, and Soleus, Sol). Muscle function was graded on a 6-point scale ranging from 0 (total paralysis) to 5 (normal muscle function), where a score of 5 indicates the ability to complete the full range of motion against resistance[3].

#### 3.2 Neurophysiological domain

In addition to the primary neurophysiological analyses reported in the manuscript, several complementary assessments were performed. The resting motor threshold (RMT) was determined from the ReFe muscle of both limbs. Ten stimuli were delivered at each stimulation intensity, starting at 30% of the stimulator output and progressively increasing the intensity. The RMT was defined as the lowest stimulation intensity capable of eliciting motor evoked potentials (MEPs) with an amplitude of at least 0.05 mV in at least 3 of 6 stimuli. This procedure was adopted to minimize participant discomfort [4]. The hot spot was located on the vertex of the skull, at point CZ on the 10-20 international positioning model[39] and the reference electrode was placed on the right patella.

Subsequently, M-waves and F-waves were assessed by electrically stimulating the posterior tibial nerve, located posterior to the medial malleolus, and recording the responses from the Abductor Hallucis (AbHa) muscle using surface EMG. The reference electrode was placed on the dorsal aspect of the foot at the base of the first metatarsal. Stimulation intensity was increased in 5–10 mA increments until the maximum M-wave amplitude was obtained. At this intensity, three responses were recorded. For F-wave assessment, stimulation intensity was set to 130% of the intensity required to elicit the maximal M-wave, and 20 responses were recorded.

### 4. Data Processing

Data analysis was performed separately for MVC, 3DGA, EMG, and MEPs, as scales scores did not need require additional processing.

#### 4.1 Force domain

Force (MVC) values were recorded directly by the hand-held dynamometer in Newtons (N). The mean of three repetitions was used for the analysis.

#### 4.2 Biomechanical domain

For the biomechanical domain (3DGA), musculoskeletal modeling was performed in OpenSim version 3.3[5] using a generic full-body model[6] featuring 23 rigid bodies, 35 degrees of freedom, and 39 virtual markers. Experimental marker trajectories and ground reaction force data were first converted to the OpenSim coordinate system. The generic model was then scaled to each subject's anthropometric proportions using the Scaling Tool based on data obtained from a static calibration trial. The complete simulation workflow is summarized in Figure S 1.

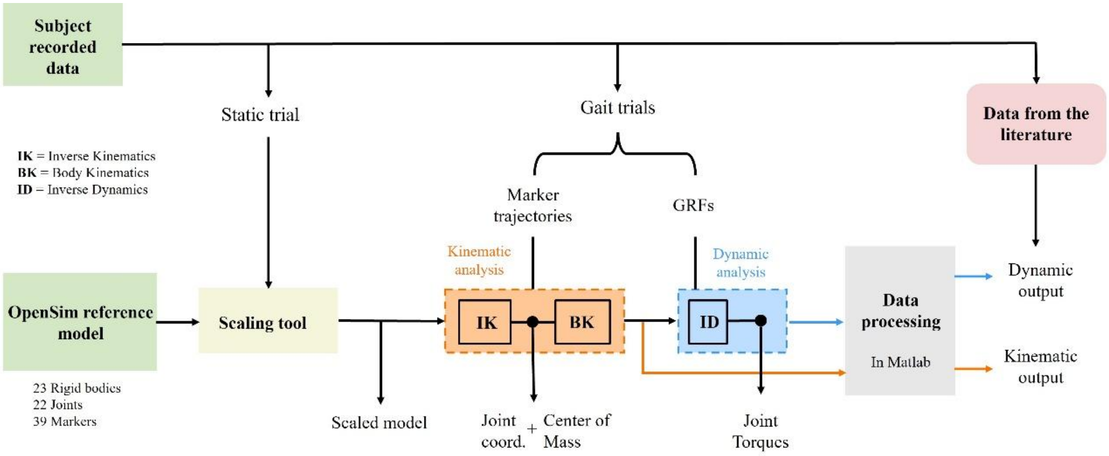


*Figure S 1. Workflow for biomechanical analysis of subject recorded data using OpenSim. Acronyms for OpenSim standard tools: IK: Inverse Kinematics, BK: Body Kinematics, ID: Inverse Dynamics.*

Joint kinematics were calculated using the Inverse Kinematics Tool for each assessment (PRE, MID, POST, and FU). The tool solves a weighted least-squares problem to find the joint angles that best match the experimental marker trajectories. This process was applied to each gait trial, generating continuous joint angle data for its full duration. Subsequently, net joint torques were calculated using the Inverse Dynamics Tool, by solving the model equations of motion with known joint kinematics (from Inverse Kinematics) and the processed force data.

The continuous joint angle and torque files from OpenSim were post-processed using custom scripts in MATLAB (R2024b). Data files were segmented based on the events manually labelled in Nexus 2.10.3 version by an experienced biomechanical expert. Right and left heel strikes were labelled based on the minimum vertical coordinate of the heel marker and right and left toe offs were labelled based on the minimum vertical coordinate of the toe marker immediately before the upward movement of the marker.

Once the data were segmented, spatio-temporal parameters were calculated. The main spatio-temporal parameters included in the main text, were: walking speed (m/s)[7], temporal metrics such as stride time[8], stance time [%GC][9], double support time [s, %GC][9], and temporal symmetry, calculated from the stance phase values[10]. Spatial metrics included step and length [m][9], step width [m][7], and spatial symmetry, computed from the step length values[10]. Additional spatio-temporal parameters included step time[9], swing time [s, %GC][9], stride length [m][8,9], symmetry of the step time, and swing[10], and cadence [steps/s][11].

The main kinematic and kinetic parameters, included in the main text were hip, knee, and ankle flexion ranges of motion (ROM)[12], and torque ranges[13]. In addition, circumduction[14] was quantified by plotting the mediolateral displacement of the ankle (relative to the pelvis) against the anteroposterior progression during the swing phase. Kinetic parameters included the hip, knee and ankle flexion torque ranges, normalized by body mass (Nm/kg)[13], and joint power ranges (W/kg)[15]. Vertical GRF, normalized by body weight (%BW), was also analysed. Weight bearing was quantified as the mean value of the vertical GRF during the stable support phase (10%-60% of GC)[16].

Postural control and efficiency were evaluated using several metrics. First, trunk and pelvis kinematics were analyzed by calculating trunk angles relative to the pelvis (e.g., Trunk Extension = Lumbar Extension - Pelvic Tilt)[17]. Second, the three-dimensional trajectory of the Center of Mass (CoM)[18] was analyzed. Finally, the Circuity Index (CI)[14] quantified the efficiency of the CoM trajectory in the horizontal plane (AP-ML) as the ratio between the actual length of the trajectory and the straight-line distance, where a value of 1 indicates optimal movement efficiency.

#### 4.3 Electromyographical domain

EMG data were analysed in Python 3.9.19. Data were exported and converted to the EUROBENCH data format (https://github.com/aremazeilles/eurobench_documentation). Afterwards, raw EMG signals were filtered with a $4^{th}$ order Butterworth bandpass filter between 20 and 400 Hz, rectified and low-pass filtered with a $2^{nd}$ order Butterworth filter at 5 Hz. The EMG envelopes of the PRE session were segmented based on the same gait events used for the 3DGA data analysis. After segmentation, the maximum EMG amplitude of each step was calculated. Then, the median of those values was computed to be used as a normalization parameter for all assessments (PRE, MID, POST and FU). The envelopes were then normalized to the median of the maximum EMG amplitude of every step of the PRE session. Finally, normalized envelopes were segmented based on the same gait events used for the 3DGA data analysis. EMG metrics were calculated considering the segmented EMG envelopes and the non-segmented but filtered EMG signals. Relevant metrics were identified from the literature[19]. Among those, the main metric considered in this study was the root mean square (RMS), which refers to the general activation level. Five additional metrics were selected from the literature[19], each representing a significant aspect of EMG activity: the difference absolute mean Values (DAMV) represents the sensitiveness of EMG to fast changes; the myopulse percentage rate (MYOP) is the portion of gait cycle in which the muscle is active; the mean absolute deviation (MAD) represents the variability of the signal; the median frequency (MDF) is related to muscle fatigue; mean power (MNP) represents the energy exerted by the muscle. MDF and MNP were calculated using the non-segmented filtered signals. The remaining metrics were calculated from the segmented envelopes. EMG metrics were calculated separately for each subject and each muscle in each assessment session.

#### 4.4 Neurophysiological domain

Neurophysiological signals were acquired using a g.USBamp biosignal amplifier (g.tec medical engineering GmbH, Edlinger, Austria). MEPs Signals were acquired with a 50-Hz notch filter, a band-pass filter between 2 and 2000 Hz, and an amplifier gain of 1000. For the F-wave and M-waves, signals were acquired with a 50-Hz notch filter, a 20–2000 Hz band-pass filter, and an amplifier gain of 500 and pulse width was set to 200 ms.

All data were analysed in Python 3.9.19. Data were exported and converted to the EUROBENCH data format, as for the EMG signals. MEPs signals were segmented based on the start of the stimulation pulse, identified with a threshold-based automatic method. Afterwards, the presence of MEPs was semi-automatically detected on a threshold-based method and a subsequent visual inspection. MEPs metrics included the MEPs peak-to-peak amplitude, if existing, and latency (calculated as the time elapsed from the peak of the stimulation pulse until the start of the MEP, identified with a semi-automatic method). MEPs amplitude and latency were calculated for each of the 3 pulses and meaned. Moreover, we calculated the percentage of F-waves that appeared when stimulating the tibial nerve, considering that we delivered 20 pulses. Finally, knowing the latency of F and M waves, we computed the Peripheral motor conduction time and the mean Central Motor Conduction Time (CMCT) following[20] considering only the pulses in which F and M waves were observed.

#### 5. Statistical Analysis

Statistical analysis was carried out to determine the most informative metrics to classify participants according to their functional walking status. Participants were divided into two groups based on their locomotor functional gains after rehabilitation: a HIGH group, comprising individuals who achieved substantial improvement, and a LOW group, comprising individuals with minimal functional change. Classification was based on two criteria: an increase of at least 3 points in the SCIM-III motor score and the ability to walk at the end of rehabilitation, with or without assistive devices, as assessed by the capacity to perform the 10MWT.

The statistical analysis comparing the two groups was performed on a cleaned feature matrix derived from the original longitudinal dataset including 3DGA, EMG, MVC,

MEPs, and clinical scales. Variables from the EMG and 3DGA domains, as well as the 10MWT scores were excluded from this specific analysis because most of the functionally dependent participants did not have the ability to walk independently, thus did not carry out the 3DGA or EMG data recording sessions. WISCI-II-derived features (SCALES_WISCI-II_max, and SCALES_WISCI-II_pref) were excluded to avoid bias, as classification was dependent on the WISCI-II scores. Finally, variables with all missing values and variables with zero variance were removed.

The classification was based on how the different metrics changed throughout the rehabilitation process. For each subject and metric, a delta value was calculated as the difference between the last available session (generally the FU session) and the first available session (generally the PRE session).

For each metric, normality was assessed using the Shapiro–Wilk test as implemented in SciPy (default parameters). Homogeneity of variances was then assessed using Levene’s test, with the median as the centering parameter, as it is less sensitive to deviations from normality compared to variance tests based on the mean. Metrics were classified as showing equal variances when the Levene p-value was $\geq 0.05$. Finally, group differences were statistically assessed using the two-sided Mann–Whitney U test, a non-parametric test used to compare distributions between groups in small samples with non-normal data. A significance level of $p < 0.05$ was used.

Given the small sample size and the clinical context, effect sizes were also reported to provide additional information on the magnitude of the differences[21]. Effect size was quantified with Hedges’ g, which provides a bias-corrected standardized mean difference suitable for small samples with similar variances, as in our case[22].

For visualization, boxplots and radar plots were generated separately for each assessment level. Radar plots were generated for each subject using subject-level normalization selected to highlight intra-subject longitudinal improvements across sessions rather than inter-participant comparison.

#### 6. Participants evolution

Ten participants completed the study. Throughout rehabilitation, the neurological level of injury for S07 and S02 changed from C3 to C7 and from C3 to C5 respectively. In S01, the AIS grade changed from B to C eight months after the injury. Regarding the assessments, S08 declined to participate in the MEPs session, reporting that the assessment was too uncomfortable. In addition, S04 and S05 switched to different robotic therapy after the MID assessment and were therefore unable to continue the study.

#### 7. Distribution of the 10 most relevant metrics

To further explore the differences identified by the effect size analysis, the distributions of the ten top-ranked metrics were examined (Figure S 2).

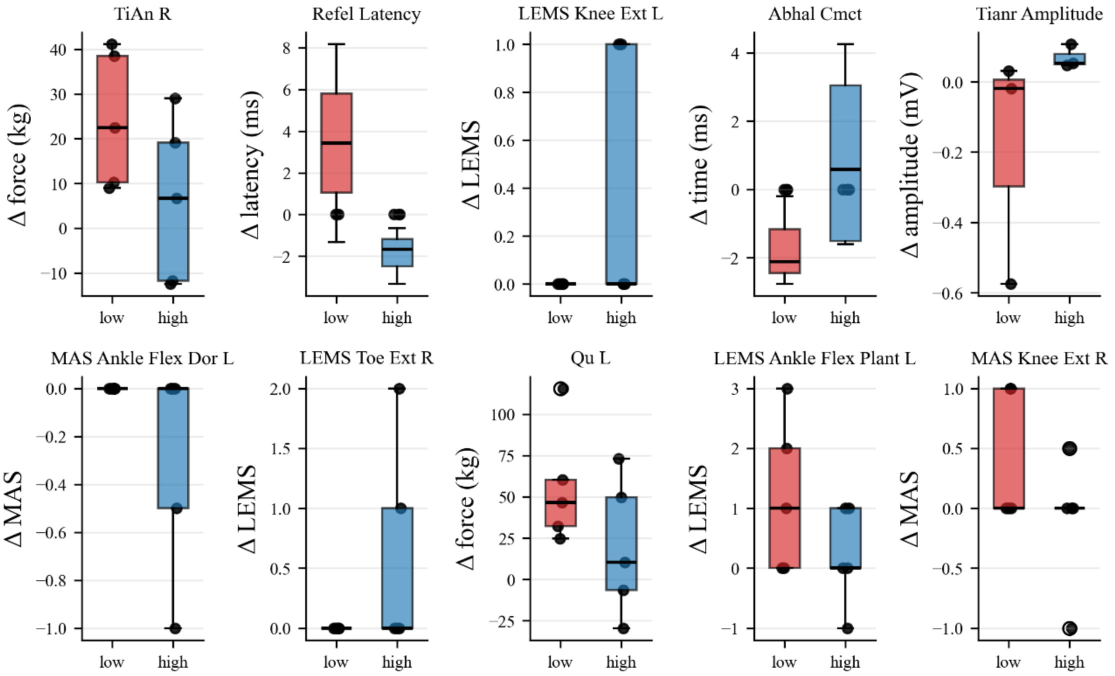


*Figure S 2. Distribution of the ten top-ranked metrics based on Hedges’ g*

For the mean latency of the ReFe MEP at 100% stimulation intensity, delta values were lower in functionally independent participants compared to functionally dependent participants. Conversely, for the mean amplitude of the tibialis anterior MEP, delta values were higher in functionally independent participants.

For MVC-based metrics, the Semitendinosus (MVC_LHa_SeTe_l) showed higher delta values in functionally dependent participants, whereas the Gluteus Medius (MVC_LGlMe_GlMe_l) showed higher values in functionally independent participants. The Biceps Femoris (MVC_LHa_BiFe_l) showed heterogeneous distributions across both groups. For spasticity (MAS), lower delta values were observed in functionally independent participants for ankle dorsiflexion and knee extension. Finally, for clinical motor scores (LEMS), higher delta values were observed in functionally independent participants across knee extension, ankle plantar flexion, toe extension, and hip flexion.

### 8. Multimodal analysis of participants with high gain

This section introduces additional considerations not included in the main text, such as additional metrics were not included in the main text due to space constraints but that remain clinically relevant. (Figure S 3), subject-specific considerations and a traffic-light figure that summarizes the improvements observed throughout domains for the participants included in the high-gain group (Figure S 4).

#### 8.1 Functional and mobility domain

Motor function, assessed by the LEMS scale (Figure S 3), generally improved for all muscle groups, reflected by a larger area at POST compared to the first session. Overall, the greatest improvements were observed for R ankle dorsiflexion (+75%) and L ankle plantarflexion (+47.5%) and R ankle plantarflexion (+42.5%). LEMS gains were greater in the low-gain group than in the high-gain group, where the corresponding improvements were reduced to 36.7%, 10% and 40%. Negative changes were observed only in participant S08. In this subject, the LEMS score for left hip flexion and right knee extension decreased from PRE to MID, after which no further changes were detected.

#### 8.2 Force domain

Although force generally improved throughout rehabilitation, changes were subject-specific. Participant S06 demonstrated improvements in muscle strength in all movements, particularly between the MID and POST assessments, with these gains being maintained at FU. This trend was not observed for the TiAn, which showed a higher value at PRE compared with the remaining assessments. S07 exhibited improvements mainly at FU, starting from overall lower PRE values in the right lower limb. In the case of S08, improvements were observed primarily between the POST and FU assessments, suggesting a continued recovery process after Lokomat treatment. Finally, S09 and S10 also showed increases in strength across most muscle groups, with FU representing the highest value among the assessment time points. However, S09 showed a higher PRE value for the right TiAn, which may be attributable to compensatory strategies. In addition, S10 showed a decrease in bilateral TiAn strength at POST and FU.

#### 8.3 Biomechanical domain

Notable improvements were observed both in spatiotemporal parameters and joint kinematics and dynamics (Figure S 3). The most notable changes were observed in participant S06, who exhibited substantial differences between PRE and MID, as well as between MID and POST assessments. From PRE to POST, S06 demonstrated an increase in step length (+16.2%) and a reduction in stride time (−52.8%), resulting in a marked improvement in gait speed (+141.7%). Conversely, no significant changes were observed between POST and FU. Improvements were also observed in joint range of motion from PRE to FU, including a 38.0% increase in left hip flexion and an 19.6% increase in left knee range of motion. Even more pronounced changes were observed in torque amplitudes, with left hip and knee flexion torques increasing by 216.9% and 247.6% respectively. For S07, the availability of only two assessments made it more difficult to identify a clear progression, although walking speed increased by 25% and step length symmetry decreased towards physiological values from 1.63 to 1.01 (-38%) from POST to FU. Participant S08, who completed all four assessments, exhibited relatively stable performance across time points, with consistent improvements observed from PRE to POST and from POST to FU. Specifically, stride time decreased by 13.5% from PRE to POST and by a further 10.7% from POST to FU. Similarly, double support time was reduced by 16.3% and 19.8% over the same intervals, respectively. No substantial changes were detected in stance phase, step width, or walking speed. In contrast, joint range of motion decreased throughout the rehabilitation process, with left hip flexion reduced by 12.9% and left knee flexion by 9.1% from PRE to FU; comparable reductions were also observed on the right side. Torque amplitudes showed inconsistent patterns, with some joints exhibiting marked increases from PRE to FU (such as right hip flexion torque, which increased by 40.3%) while others demonstrated notable increases of up to 34.2%. The spatiotemporal results of participants S09 and S10 were similar. From MID to FU, both showed improved gait speed (66.7% and 33.3% respectively), together with reduced double support (-39.2% and -22.2% respectively) and stride time (-24% and -12.2% respectively). Although no clear improvement in symmetry was observed, the findings suggest a more functional gait pattern. Regarding range of motion, S09 showed an increased bilateral RoM for knee flexion (20.9% for the left side and 15.7% for the right side) and ankle dorsiflexion (26.4% for the left side and 14.1 % for the right side), and right hip range of motion (+6.3%), but with a reduced left hip range of motion (-22.0%). Apart from right hip flexion, torque ranges increased from 43.8% (left ankle dorsiflexion) to 63.2% for right knee flexion. For participant S10, the main RoM changes was observed in left hip flexion (+29.4%). Similar changes were observed for torque ranges, although for some joint torque increase by more than 25 % (hip flexion) and other decreased by more than 15% (knee flexion and right ankle flexion). The main change was observed at the level of the left ankle, for which a change of 229% was observed from PRE to FU.

#### 8.4 Electromyographical domain

Inter-subject variability was significant in the EMG domain. For example, for R TrSu, some participants showed large increases (e.g., +303.6% in S07), whereas others exhibited decreases (e.g., −26.9% in S08). Subject-specific results also show intra-subject variability: although S06 showed a very high increase of activity at the R GlMe (+994.5%), L BiFe (+125.2%) and LTiAn (+113.2%), no changes were observed in other muscles, such as R TrSu (+2.8%). On the other hand, S07, despite having only two assessments, showed an increased RMS at the level of R TrSu (+303.6%), but no changes of L BiFe (+0.1%). The most atypical findings were observed in participant S08, for whom RMS values did not show a meaningful increase and exhibited high variability across assessments. Notably, a progressive reduction in muscle activity was observed in the RTiAn (−93.5%) and the right ReFe (−34.7%) from PRE to FU. The anomalous behaviour of the left BiFe at MID may be attributable to compensatory movements, as it is not consistent with the patterns observed in the other assessment points for this participant. The remaining participants, S09 and S10, showed a progressive enlargement of the radar plot area across all evaluated muscles between MID and POST. However, S09 demonstrated further improvement from POST to FU (+113.2% for L TiAn), whereas S10 exhibited no substantial changes beyond POST.

Regarding the EMG median frequency (Figure S 3), the general trend is towards a median frequency reduction, which is very clear and consistent for participants S06, S08 and S09 (median frequency reduction of 57.5%, 22.8% and 31.8% for L BiFe respectively), but less clear for the remaining subjects (median frequency reduction of 3.9% for S10 and increase of 4.8% for S07).

#### 8.5 Neurophysiological domain

Neurophysiology results were also subject-specific. In S06, MEP amplitudes increased throughout the intervention period. From PRE to POST, MEPs amplitude increased by 23.0% for left ReFe, 103.0% for right TiAn, 17.1% for right AbHa. A general amplitude reduction was observed between the POST and FU assessments (-32.4% for left ReFe, -32.0% for right TiAn, -14.3% for right AbHa). It is also noteworthy that the MID assessment showed lower MEP amplitudes compared with the other evaluation time points. In the case of participant S07, no MEPs were detected in the right ReFe across any assessment, and MEPs in the right TiAn were only observed during the POST assessment, but the remaining muscles showed a solid increased from PRE to POST. Specifically, this participant showed significant changes mainly from MID to POST at left TiAn (200.6%), left AbHa (53.1%) and right AbHa (211.5%). The last two muscles showed further changes from POST to FU (70.2% for left AbHa and 76.3% for right AbHa). S08 completed only one MEP assessment, as the participant declined further evaluations due to discomfort; therefore, progression could not be assessed. In the case of participant S09, the results indicate inconsistent changes. Amplitudes at POST were significantly lower than at PRE (e.g., -41.7% for right AbHa and -45.5% for left AbHa). However, FU values exceeded PRE levels, with increases of approximately 30% observed in some muscles (33.1% for left AbHa, 35.1% for right AbHa, 24% right TiAn). Additionally, MEPs at 100% stimulus intensity were not available for the MID session, as the participant declined to undergo stimulation at that level. In S10, the main changes were observed between POST and FU sessions. MEP amplitude increased by 164.7%, 209.2% and 34.7% respectively for left AbHa, right AbHa and right TiAn.

Across all subjects, no consistent changes were observed in MEP latencies, CMCT, RMT, or %F-waves (Figure S 3). Nevertheless, some improvements were noted in specific cases, including an increase in left %F-waves in S06 (25.0 % from PRE to FU), a decrease in left RMT in S07 (−19.4 % from MID to FU), and a reduction in left CMCT in S07 (−19.4 % from PRE to FU).

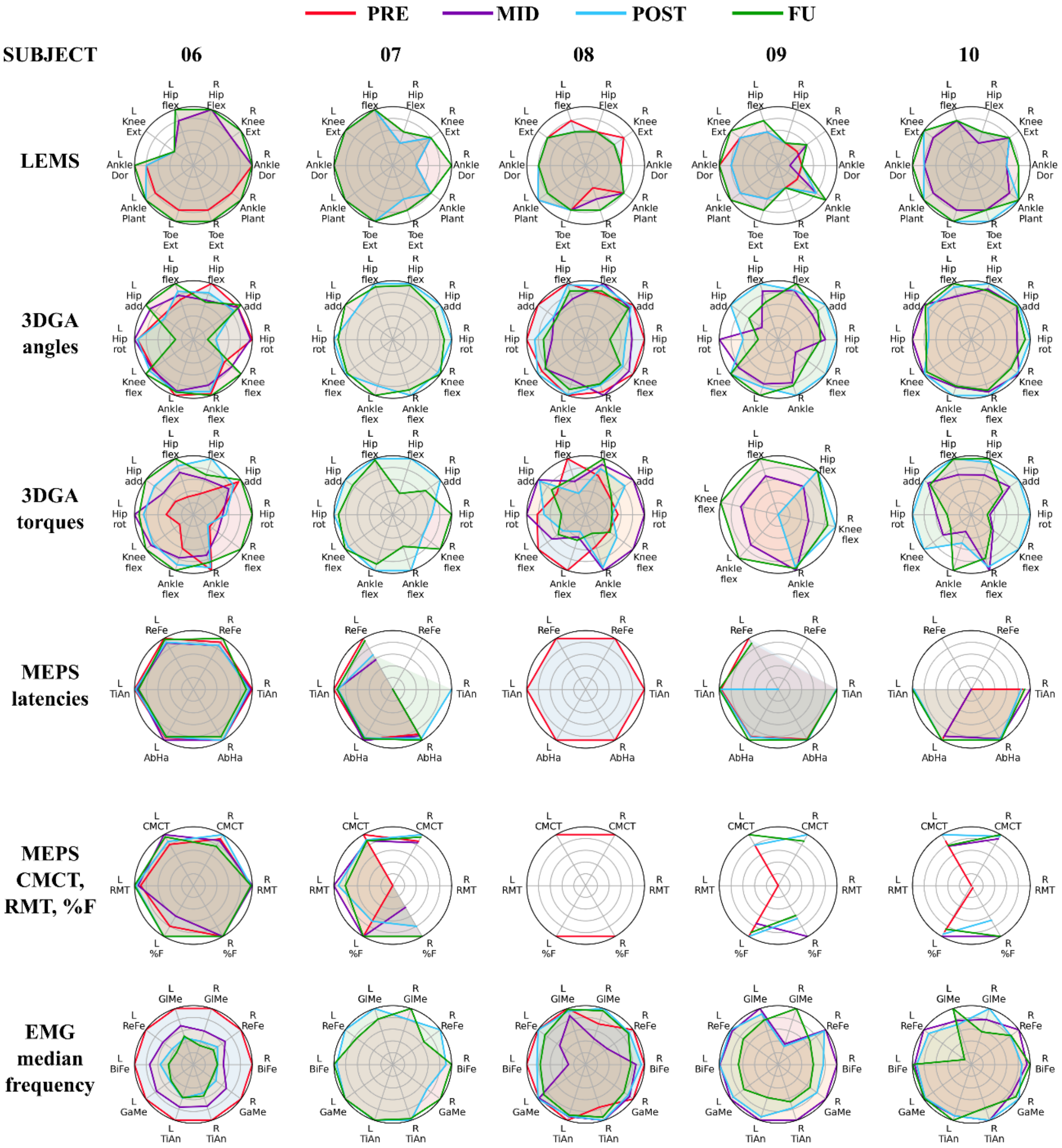


*Figure S 3 Radar plots of extra metrics results of the participants in the high-gain group. LEMS, Lower Extremity Motor Score; 3DGA, 3-Dimensional Gait Analysis; MEPs, Motor Evoked Potentials; CMCT, Central Motor Conduction Time; RMT, Resting Motor Thershold; %F, percentage of F-wave persistence; EMG, Electromyography.*

As a summary, all participants demonstrated improvements across most domains throughout the rehabilitation program, although positive changes were not consistently observed in every domain for every individual. Participant S06 exhibited marked improvements across all assessed domains; however, MEP measures did not reveal clinically relevant changes. MEPs were not assessed in S08, who also failed to show consistent improvements in EMG outcomes. Participants S07, S09, and S10 demonstrated improvements across all domains, although the magnitude of changes varied. For example, S07 showed comparatively smaller improvements in 3D gait analysis outcomes, whereas S09 exhibited more modest changes in EMG-related measures. Figure S 4 summarizes these results using a traffic-light color-coding scheme

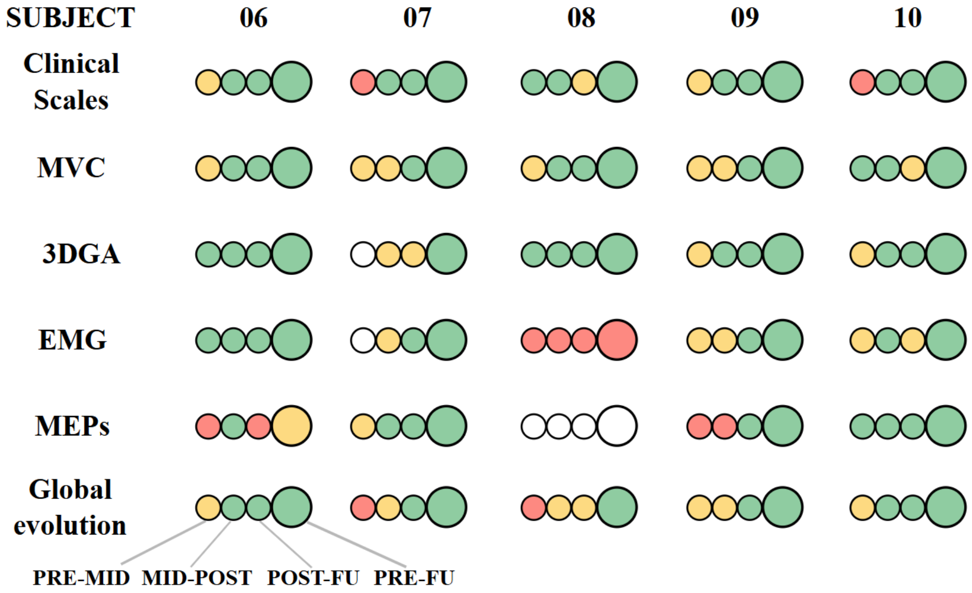


*Figure S 4 Traffic-light summary of outcomes across scales and participants. Green indicates evidence of improvement, yellow indicates equivocal or uncertain improvement, red indicates no improvement, and white indicates that the tests were not performed, therefore, there is insufficient information to determine improvement.*

#### 5. References


1. Bohannon, R. W. & Smith, M. B. Interrater reliability of a modified Ashworth scale of muscle spasticity. *Phys. Ther.* **67**, 206–207 (1987).

2. Akpinar, P. *et al.* Reliability of the Modified Ashworth Scale and Modified Tardieu Scale in patients with spinal cord injuries. *Spinal Cord 2017 55:10* **55**, 944–949 (2017).

3. Rupp, R. *et al.* International Standards for Neurological Classification of Spinal Cord InjuryRevised 2019. *Top. Spinal Cord Inj. Rehabil.* **27**, 1–22 (2021).

4. Temesi, J., Gruet, M., Rupp, T., Verges, S. & Millet, G. Y. Resting and active motor thresholds versus stimulus-response curves to determine transcranial magnetic stimulation intensity in quadriceps femoris. *J. Neuroeng. Rehabil.* **11**, (2014).

5. Delp, S. L. *et al.* OpenSim: open-source software to create and analyze dynamic simulations of movement. *IEEE Trans. Biomed. Eng.* **54**, 1940–1950 (2007).

6. Catelli, D. S., Wesseling, M., Jonkers, I. & Lamontagne, M. A musculoskeletal model customized for squatting task. *Comput. Methods Biomech. Biomed. Engin.* **22**, 21–24 (2019).

7. Gómez-Pérez, C. *et al.* Relationship between spatiotemporal parameters and clinical outcomes in children with bilateral spastic cerebral palsy: Clinical interpretation proposal. *Journal of Orthopaedic Science* **28**, 1136–1142 (2023).

8. Carcreff, L. *et al.* Comparison of gait characteristics between clinical and daily life settings in children with cerebral palsy. *Sci. Rep.* **10**, (2020).

9. Hollman, J. H., McDade, E. M. & Petersen, R. C. Normative spatiotemporal gait parameters in older adults. *Gait Posture* **34**, 111–118 (2011).

10. Viteckova, S. *et al.* Gait symmetry measures: A review of current and prospective methods. *Biomed. Signal Process. Control* **42**, 89–100 (2018).

11. Zijlstra, W. & Hof, A. L. Assessment of spatio-temporal gait parameters from trunk accelerations during human walking. *Gait Posture* **18**, 1–10 (2003).

12. Brambilla, C. *et al.* Biomechanical Analysis of Human Gait When Changing Velocity and Carried Loads: Simulation Study with OpenSim. *Biology (Basel).* **13**, (2024).

13. Moreira, L., Figueiredo, J., Fonseca, P., Vilas-Boas, J. P. & Santos, C. P. Lower limb kinematic, kinetic, and EMG data from young healthy humans during walking at controlled speeds. *Sci. Data* **8**, (2021).

14. Rodríguez-Fernández, A. *et al.* Comparing walking with knee-ankle-foot orthoses and a knee-powered exoskeleton after spinal cord injury: a randomized, crossover clinical trial. *Sci. Rep.* **12**, (2022).

15. Devita, P. & Hortobagyi, T. *Age Causes a Redistribution of Joint Torques and Powers during Gait*. *J Appl Physiol* vol. 88 http://www.jap.org (2000).

16. Mündermann, A., Dyrby, C. O. & Andriacchi, T. P. Secondary gait changes in patients with medial compartment knee osteoarthritis: Increased load at the ankle, knee, and hip during walking. *Arthritis Rheum.* **52**, 2835–2844 (2005).

17. Ceccato, J. C., de Sèze, M., Azevedo, C. & Cazalets, J. R. Comparison of trunk activity during gait initiation and walking in humans. *PLoS One* **4**, (2009).

18. Uchida Thomas K and Delp Scott L. *Biomechanics of Movement. The Science of Sports, Robotics, and Rehabilitation.* https://lccn.loc.gov/2019050152 (2020).

19. López-Gómez, S. *et al.* Longitudinal evaluation of electromyographic patterns during gait in a stroke survivor throughout 2-month robotic rehabilitation. in *Actas XLIII Congreso Anual de la Sociedad Española de Ingeniería Biomédica (CASEIB 2025)* 736–739 (Zaragoza (Spain), 2025).

20. Mano, Y. *et al.* Central motor conductivity in aged people. *Intern. Med.* **31**, 1084–1087 (1992).

21. Sullivan, G. M. & Feinn, R. Using Effect Size—or Why the P Value Is Not Enough. *J. Grad. Med. Educ.* **4**, 279 (2012).

22. Hedges, L. V. Distribution Theory for Glass’s Estimator of Effect size and Related Estimators. *Journal of Educational Statistics* **6**, 107–128 (1981).
